# Validation of an accelerometry-based step counter in infants with and without Down syndrome during natural activity

**DOI:** 10.64898/2026.12.22.26371283

**Authors:** Juliette H. Pope, Florencia Enriques, Christina M. Hospodar, Kari S. Kretch

## Abstract

**Aims:** Real-world stepping in infants represents key information about performance and practice. We aimed to validate a step counter in infants with and without Down syndrome during natural activity.

**Methods:** Twenty-five infants with typical development and 22 infants with Down syndrome participated; all could walk independently or take supported steps. Infants wore a Modus StepWatch during 20 minutes of free play. From video, researchers counted steps in 10-second bins and identified bins containing non-standard stepping and non-upright locomotion. Intraclass correlation coefficients (ICC) assessed agreement between StepWatch and human-counted steps overall, by walking status, and by diagnostic group. Signed differences assessed accuracy for bins containing non-standard steps and non-upright locomotion. ICCs were recalculated after filtering data to only include time spent in an upright posture.

**Results:** Accuracy was excellent for children with typical development, Down syndrome, and walkers, and good for cruisers. The StepWatch undercounted non-standard steps and overcounted during non-upright locomotion. Filtering by upright time improved overall agreement for cruisers.

**Conclusions:** The StepWatch is a valid tool for measuring real-world stepping in infants with and without Down syndrome, particularly when combined with information about upright posture. This tool allows researchers and clinicians to measure stepping performance in daily life.

---

Real-world stepping is a fundamental component of mobility, enabling people to navigate their environments, engage in daily activities, and participate in their communities. Real-world stepping represents a *performance*-based metric of walking activity. Rehabilitation research suggests that measures of *capacity* (what a person can do in a standardized assessment) do not always accurately reflect *performance* (what a person actually does in their daily life) (Giannouli et al., 2016; Halma et al., 2020; Lang et al., 2023). Real-world stepping can be measured via wearable step counters, which use accelerometers with pre-defined motion algorithms or thresholds to detect steps. These devices have been employed in a variety of populations, including healthy older adults (Hergenroeder et al., 2018), adults post-stroke (Garcia Oliveira et al., 2022; Hayes et al., 2024), adults with lower limb amputation (Smith & Guerra, 2021) or vestibular disorders (Wellons et al., 2021), and children with cerebral palsy (O’Neil et al., 2016).

## Stepping Activity in Infants and Toddlers

Although stepping activity is frequently measured in adults, less is known about everyday stepping in early walking development. Everyday stepping provides information about the amount of practice infants and toddlers accumulate. This stepping practice is critical for walking development: Over months of walking experience, infants show rapid improvements in gait metrics (Adolph et al., 2012; Hospodar et al., 2021) and in the ability to navigate challenging terrain (Kretch & Adolph, 2013; Schmuckler, 1996). Quantifying everyday stepping practice could provide insights into how practice helps children become skilled, adaptive walkers.

However, to date, stepping activity in infants and toddlers has only been measured by manual video coding—a human observer counting every step—during brief observation sessions (Adolph et al., 2012; Lee et al., 2018; Schneider et al., 2025). We lack tools to measure infant stepping in everyday life over longer periods of time. Research grade step counters have been validated in older children (Bjornson et al., 2010; McDonald et al., 2005; Song et al., 2006), but their validity in infants remains unknown.

Several characteristics of early stepping may present challenges for step detection. Infants and toddlers engage in stepping patterns that deviate from standard gait: non-continuous, multi-directional walking bouts, with many stops and starts (Adolph et al., 2003; Lee et al., 2018). Before independent walking, children take steps while cruising (holding onto furniture and stepping sideways) or with handheld support. Therefore, the irregular steps of pre-walking and newly walking infants may not be easily identified by algorithms developed for more mature gait patterns. Infants also crawl, which may be erroneously counted as stepping by automated algorithms.

### Stepping Activity in Down Syndrome

Down syndrome (DS) is a genetic condition that causes neuromuscular and musculoskeletal impairments that affect walking development, including hypotonia, ligamentous laxity, and reduced muscle strength (Jain et al., 2022). Children with DS begin to walk independently on average about one year later than children with typical development (TD) (Palisano et al., 2001; Winders et al., 2019). Children with DS also exhibit slower maturation of gait characteristics than children with TD (Kubo & Ulrich, 2006; Looper et al., 2006).

Measuring natural stepping activity can advance our understanding of disrupted walking development in DS. Although gait development in DS has been well characterized, existing research has largely been limited to measures of capacity, with little known about everyday walking performance. Video-coded observations found that 10-21-month-old infants with DS spend limited time in motion (Sutter et al., 2026), and accelerometer studies suggest that overall physical activity is reduced in individuals with DS across the lifespan (Fox et al., 2019; Oreskovic et al., 2020; Yang et al., 2024). Objective measurements of everyday stepping activity could determine whether the quantity of daily practice is impacted in DS and how practice relates to walking outcomes.

In addition to advancing research on locomotor development in DS, a step-counting device that is valid for infants and toddlers could be a valuable clinical tool. Measuring real-world stepping could allow early intervention providers to set daily stepping goals, monitor adherence to home programs, and track changes over time in walking performance. Because early intervention is specifically intended to support infant development through participation in everyday routines (Cripe & Venn, 1997), the ability to measure everyday activity provides particularly relevant information that could improve care.

### Current Study

The purpose of the current study was to assess agreement between automated step counts from a wearable device and ground-truth step counts from manual counting during natural activity in infants with and without DS. For our wearable step counter, we selected the StepWatch (Modus Health), an ankle-mounted device that has demonstrated accuracy across a variety of populations. The StepWatch is more accurate than other step counters (Smith & Guerra, 2021; Hergenroeder et al., 2018; Toth et al., 2018), especially at slower walking speeds (Treacy et al., 2017). The StepWatch also provides the option to adjust settings, allowing for individual calibration, which may be important for populations with atypical gait characteristics.

Importantly, in contrast to previous validations of step counters in adults and older children, we assessed accuracy during natural, unrestricted activity rather than continuous walking on a straight path or treadmill. Because the long-term goal of this work is to assess stepping in children’s real-life environments, we sought to validate the StepWatch in a setting that mimicked those conditions. Therefore, we measured stepping activity during a 20-minute free play observation in an open playroom environment.

First, we aimed to determine whether the StepWatch can accurately identify individual differences in stepping frequency during natural activity by assessing between-infant agreement with manually-counted steps over the full 20-minute observation. Second, we aimed to determine whether the StepWatch can accurately measure how stepping frequency varies across time by assessing within-infant agreement with manually-counted steps within smaller time windows (10 seconds and 1 minute). Third, we aimed to determine whether StepWatch accuracy was impacted by individual factors including walking status (cruiser vs. independent walker), walking skill, and Down syndrome diagnosis. Finally, we aimed to identify movement types that impact StepWatch accuracy by assessing agreement with manually coded steps during windows that did or did not contain non-standard steps or non-upright locomotion.

## Method

### Participants

Forty-seven infants, 25 with TD and 22 with DS, were recruited from the greater Los Angeles area (see Table 1 for demographic information). Infants with TD were full-term and had no developmental delays or disabilities. Infants with TD were recruited via social media advertisements, and infants with DS were recruited through medical records from a local children’s hospital. Families received a $30 gift card for participating.

**Table 1.** Participant Demographics.

|  | Typical development<br>(*n* = 25) | Down syndrome<br>(*n* = 22) |
|---|---|---|
| Age in months, mean (range) | 12.59 (8.84 - 17.84) | 22.49 (12.75 – 34.72) |
| **Sex, n (%)** |  |  |
| Female | 10 (40.0 %) | 12 (54.5 %) |
| Male | 15 (60.0 %) | 10 (45.5 %) |
| **Race, n (%)** |  |  |
| Asian | 5 (20.0 %) | 1 (4.5 %) |
| Native Hawaiian or Other Pacific Islander | 0 (0.0 %) | 0 (0.0 %) |
| Black or African American | 1 (4.0 %) | 1 (4.5 %) |
| White | 12 (48.0 %) | 12 (54.5 %) |
| More than one race | 6 (24.0 %) | 1 (4.5 %) |
| Unknown or not reported | 1 (4.0 %) | 7 (31.8 %) |
| **Ethnicity, n (%)** |  |  |
| Hispanic or Latino | 11 (44.0 %) | 18 (81.8 %) |
| Not Hispanic or Latino | 14 (56.0 %) | 3 (13.6 %) |
| Unknown or not reported | 0 (0.0 %) | 1 (4.5 %) |

Twelve infants with TD and eight infants with DS were *cruisers*—able to take 5 cruising steps but not able to walk independently. Thirteen infants with TD and 14 infants with DS were *walkers*—able to walk independently across the length of a room. Data from two additional infants was collected but excluded from analysis: one due to researcher error and one because of a technical error.

All study procedures were reviewed and approved by the University of Southern California institutional review board (UP-24-00026).

### Procedure

At the start of the session, caregivers provided written informed consent. Infants were then fitted with a StepWatch and participated in a free play observation and motor skill assessment.

### StepWatch Setup

We used a Modus StepWatch 5, the newest and smallest version of the StepWatch device (42×49×13 mm, 20g). To secure the StepWatch on children’s ankles we tested several different band designs: 23 children used a size-adjustable strap (Figure 1A), and 24 children used an elasticated band with an internal pocket (Figure 1A-B). For all children, the StepWatch was worn on the right ankle. The StepWatch was set up using the “Advanced Settings” option in the Modus RE app to give researchers full control over the calibration parameters. The StepWatch uses two adjustable parameters to calibrate the step detection algorithm: sensitivity and cadence. Pilot testing revealed that there was a limited range of sensitivity values that were appropriate for infant stepping, so all participants were given the same initial sensitivity value (7). The initial cadence value was set by measuring infants’ recumbent height and using a custom-made reference table of the manufacturer-recommended cadence values.

**Figure 1.**
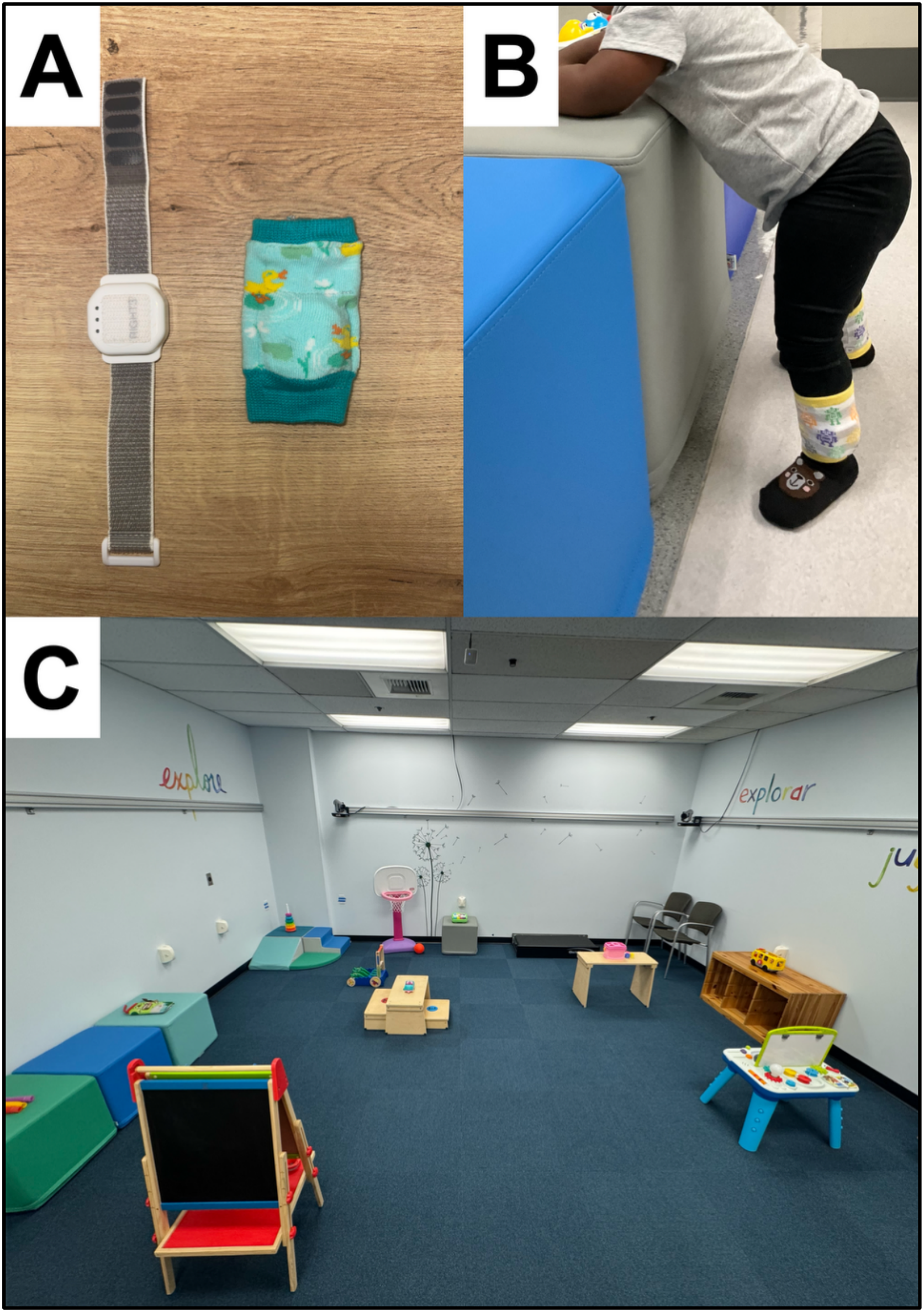
(A) StepWatch adjustable strap (left) and elasticated band (right). (B) Child wearing StepWatch in elasticated band. (C) Lab playroom setup.

A one-minute observation period was conducted to verify the settings. A researcher manually counted steps taken on the right foot using a hand-held tally counter and compared it to the number of steps counted by the StepWatch. If the counts differed by more than two steps, we modified the parameters. If the StepWatch undercounted, the cadence was lowered by one. If the StepWatch overcounted, the cadence was increased by one. This procedure was repeated until the StepWatch and manual counts were within two steps. Sensitivity was only adjusted (from 7 to 8) in cases of extreme overcounting.

### Free Play Observation

Infants and caregivers were given 20 minutes to play in a laboratory playroom filled with toys and furniture (Figure 1C); caregivers were instructed to “play how you normally would.” Free play was video recorded from four stationary cameras placed around the room and a handheld camera.

### Walking Skill Assessment

Following the free play session, we assessed walking skill using the Walking, Running, and Jumping dimension of the Gross Motor Function Measure-88 (GMFM; Russell et al., 1989), a standardized assessment of gross motor skill that has been validated for children with DS (Russell et al., 1998). The Walking, Running, and Jumping dimension contains 24 items scored on a 0-3 scale, including cruising, walking forward while carrying a large object, and stepping over a stick at knee level.

### StepWatch Data

The StepWatch provides two types of data output: step counts in time-stamped bins (ranging from 10 seconds to one minute), and time stamps of individual steps (with one-second precision). We used data in 10-second and 1-minute bins to determine how accuracy varies across time within sessions, and individual time steps to link stepping activity to events (i.e., posture) that do not align with fixed bins.

### Video Coding

To synchronize the video data to the StepWatch data, the researcher video recorded the clock time on the iPad at the top of a minute. To obtain temporally specific ground truth step counts, we divided the videos into 10-second bins (corresponding to the StepWatch bins) and used Datavyu software to code the following behaviors for each bin. A secondary coder scored 25% of each video to assess interrater reliability.

### Step Counts

The coders scored the total *number of steps* taken on the right foot in each 10-second bin. A step was defined as any movement where the plantar surface of the foot lifted then re-contacted the floor, or the foot slid across the floor, while the child was in a fully upright (standing) posture. Interrater reliability was excellent (mean ICC = 0.990, range: 0.895 - 1).

### Step Characteristics

To determine if stepping characteristics affected accuracy, coders also dichotomously scored whether each 10-second bin contained or did not contain certain types of steps. *Non-forward* steps were steps where the ending location of the foot was not anterior to the starting location of the foot (e.g., sideways, backwards, or in place). *Supported* steps were steps taken using external body weight support (e.g., from furniture, a push toy, or caregivers’ hands). *Shuffle* steps were steps where the surface of the foot never lifted off the floor. *Tiptoe* steps were steps where the heel did not contact the floor upon landing. Coders had an average kappa of 0.937 for forward steps (range: 0.792-1), 0.879 for supported steps (0-1), 0.902 for shuffle steps (range: 0.625-1), and 0.852 for tiptoe steps (range: 0-1). For support, one participant had a kappa of 0, and for tiptoe steps, two participants had kappa values of 0. In all three cases, there was only one observed bin containing that step type. The next lowest kappa for supported steps was 0.679, and for tiptoe steps was 0.636.

Due to the laborious nature of this code, coders only scored the categories for a subset of infants. 19 infants with TD and 18 infants with DS were coded for supported, shuffle, and tiptoe steps; 12 infants with TD and 9 infants with DS were also coded for non-forward steps.

### Upright Time

To determine if filtering to only upright time improves StepWatch accuracy, coders identified all times when infants were upright. An *upright* posture was defined as when the infant had both feet on the floor or other surface, and their trunk angle was greater than parallel to the surface. Coders had an average kappa of 0.947 (range: 0-0.999). For 46 out of 47 participants, the range was 0.657-0.999. One participant had a kappa of 0, as the primary coder identified the entire time as non-upright while the reliability coder identified one brief window of upright time. The percent agreement for this participant was 99.6%.

### Non-Upright Locomotion

To identify whether the StepWatch incorrectly counted steps during non-upright locomotion, coders scored every bout of non-upright locomotion (crawling, bottom scooting, etc.) during free play. A non-upright locomotion bout was defined as taking place in a non-upright posture and having at least two full cycles of movement. Coders had an average kappa of 0.931 (range: 0.645-1).

### Data Analysis

All analyses were conducted in R using the packages and functions described below.

### StepWatch Accuracy: Overall Agreement

To assess whether the StepWatch accurately measured individual differences in step counts (i.e., identifying infants who walked more vs. infants who walked less), we summed the total number of steps counted by the human coders, and the total number of steps counted by the StepWatch, during the 20-minute observation. From these values (one of each per infant), we calculated a one-way random-effects, absolute agreement, single-measures Intraclass Correlation Coefficient (ICC) using the *icc* function from the *irr* package (Gamer et al., 2019). Separate ICC values were also calculated for subgroups of cruisers, walkers, infants with DS, and infants with TD. ICC values below 0.5 are considered poor, values between 0.5 and 0.75 are moderate, values between 0.75 and 0.9 are good, and values above 0.9 are considered excellent (Koo & Li, 2016).

### StepWatch Accuracy: Bin-Level Agreement

To assess whether the StepWatch accurately measured differences across time (i.e., identifying times within the session when the infant walked more vs. less), we calculated individual ICC values for each infant, comparing the number of steps counted by the StepWatch and human coders in each 10-second and 1-minute bin. We examined whether bin-level accuracy differed based on walking status and walking skill by fitting linear regression models (*lm* function from the *lme4* package; Bates et al., 2015)—one for 10-s bins and one for 1-min bins— with ICC as the outcome variable and group (DS or TD), walking status (walker or cruiser), and GMFM score as the predictors. To determine whether effects of walking status or walking skill differed for infants with TD and DS, models also included group*walking status and group*GMFM interaction terms. Group and walking status were dummy coded as 0/1 (0 representing TD and cruisers), and all variables were centered at the mean so that coefficients represent main effects.

### Contributors to Accuracy: Impact of Non-Standard Steps and Non-Upright Locomotion

We predicted that the StepWatch would undercount steps in certain cases (non-standard steps like shuffle steps or tiptoe steps) and would overcount steps in other cases (non-upright locomotion). To analyze this, we calculated signed differences for each 10-second bin by taking the number of steps counted by the StepWatch minus the number of steps counted by human coders; positive numbers indicate the StepWatch overcounted, and negative numbers indicate the StepWatch undercounted.

To determine whether non-standard steps or non-upright locomotion affected StepWatch accuracy, we fit a linear mixed effects model (*lmer* function from the *lme4* package; Bates et al., 2015) with the signed difference as the outcome measure and the presence of non-standard step characteristics and non-upright locomotion as the predictors. The model contained a random intercept for participant.

## Data Availability

All data, analysis code, and protocols are available on Zenodo at 10.5281/zenodo.25362055.

## Generative Artificial Intelligence

The authors used ChatGPT (version: GPT-6.1) to suggest code for data wrangling and creating figures. All code was reviewed and edited as needed, and plots were compared with raw data to confirm accuracy. Artificial intelligence was not used for any other purposes.

## Results

To assess if band type influenced StepWatch accuracy, we fit a linear regression model with band type as the predictor and individual ICC values as the outcome measure. No differences in StepWatch accuracy were observed (*B* =-0.01, *p* = 0.87), so all further analyses were collapsed across band types.

### Overall Agreement

The overall ICC value comparing steps counted by the StepWatch and steps counted by human coders for all infants was 0.972, indicating excellent agreement between the StepWatch and ground-truth step totals (Figure 2A; Supplemental Table 2).

**Figure 2.**
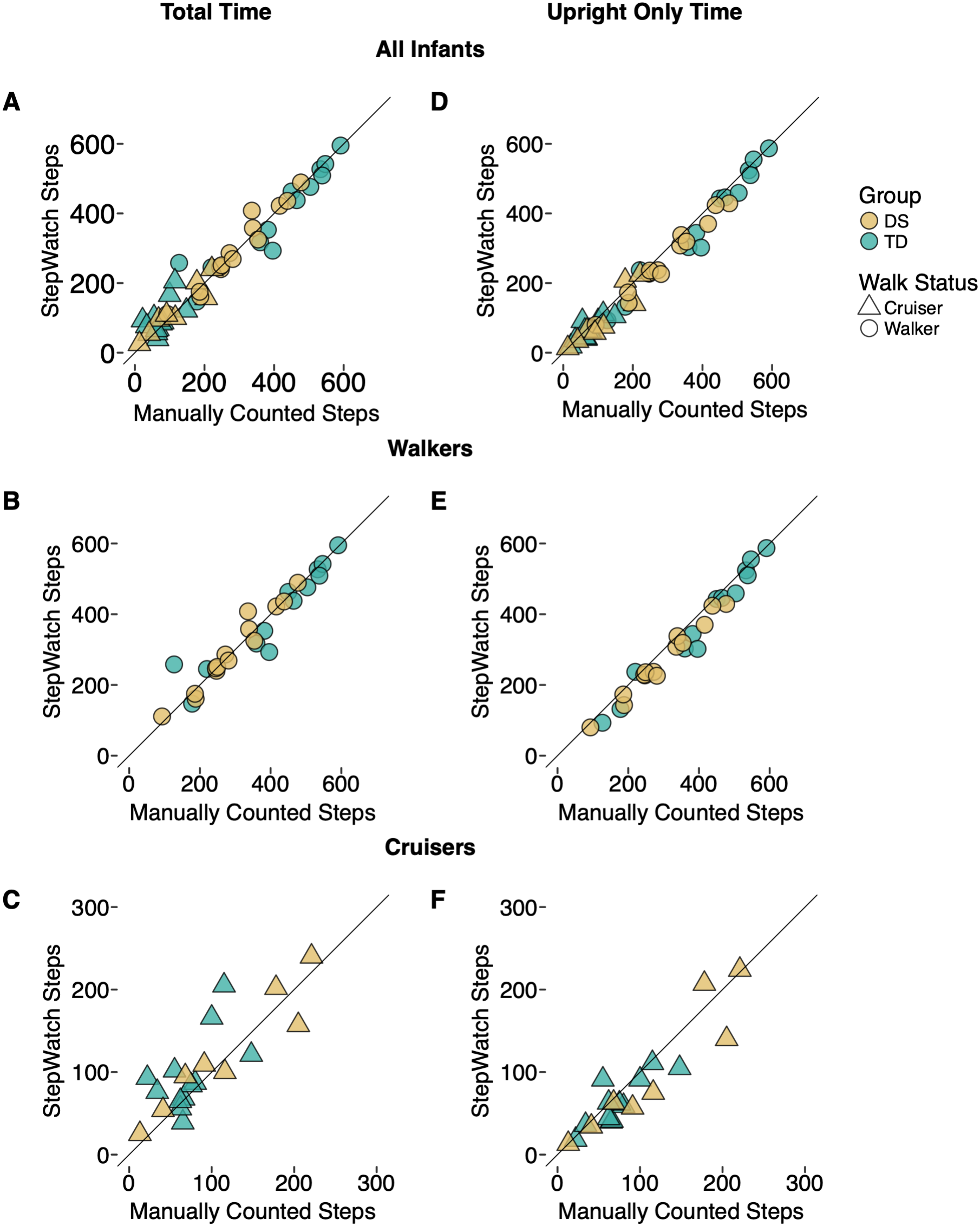
Left column: Total number of human-counted vs. StepWatch-counted steps over the full 20-minute play session, for (A) all infants, (B) walkers only, and (C) cruisers only. Right column: Total number of human-counted vs. StepWatch-counted steps during periods coded as upright, for (D) all infants, (E) walkers only, and (F) cruisers only. Each symbol represents one infant. TD = typical development; DS = Down syndrome.

Split by walking status, the overall ICC value for walkers was 0.957 and for cruisers was 0.797 (Figure 2B-C). Split by group, the overall ICC value for infants with TD was 0.969 and for infants with DS was 0.982. These values indicate excellent agreement for walkers, infants with TD, and infants with DS, and good agreement for cruisers.

### Bin-Level Agreement

Figure 3 shows that the individual ICC values for both bin sizes were generally good to excellent for walkers but varied substantially for cruisers. For 10-s bins, 20 walkers and 1 cruiser were excellent, 6 walkers and 5 cruisers were good, 1 walker and 9 cruisers were moderate, and 5 cruisers were poor. The regression confirmed that ICCs were higher for walkers than cruisers, and higher for children with DS than TD (Table 2). Although visual inspection of the data suggests the group difference is largely seen in the cruisers, the group*walking status interaction was not significant. Controlling for walking status, there was no effect of GMFM score and no group*GMFM interaction, suggesting that the primary determinant of within-infant accuracy across time was walking status.

**Figure 3.**
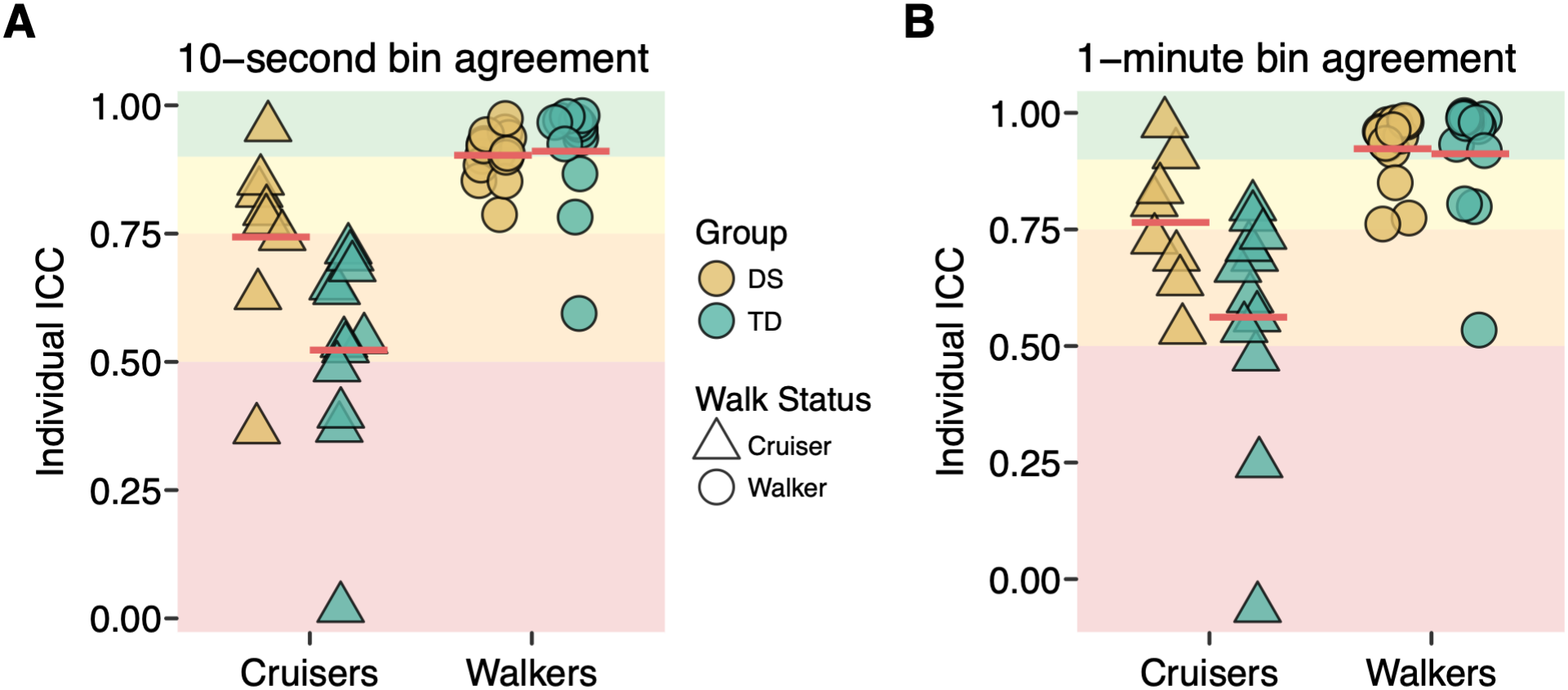
Individual ICC values for (A) 10-second bins and (B) 1-minute bins. Each symbol represents one infant, and red lines represent the subgroup mean. Colored bands in the background represent ICC ranges for poor (red), moderate (orange), good (yellow), and excellent (green) agreement (Koo & Li, 2016).

**Table 2.**
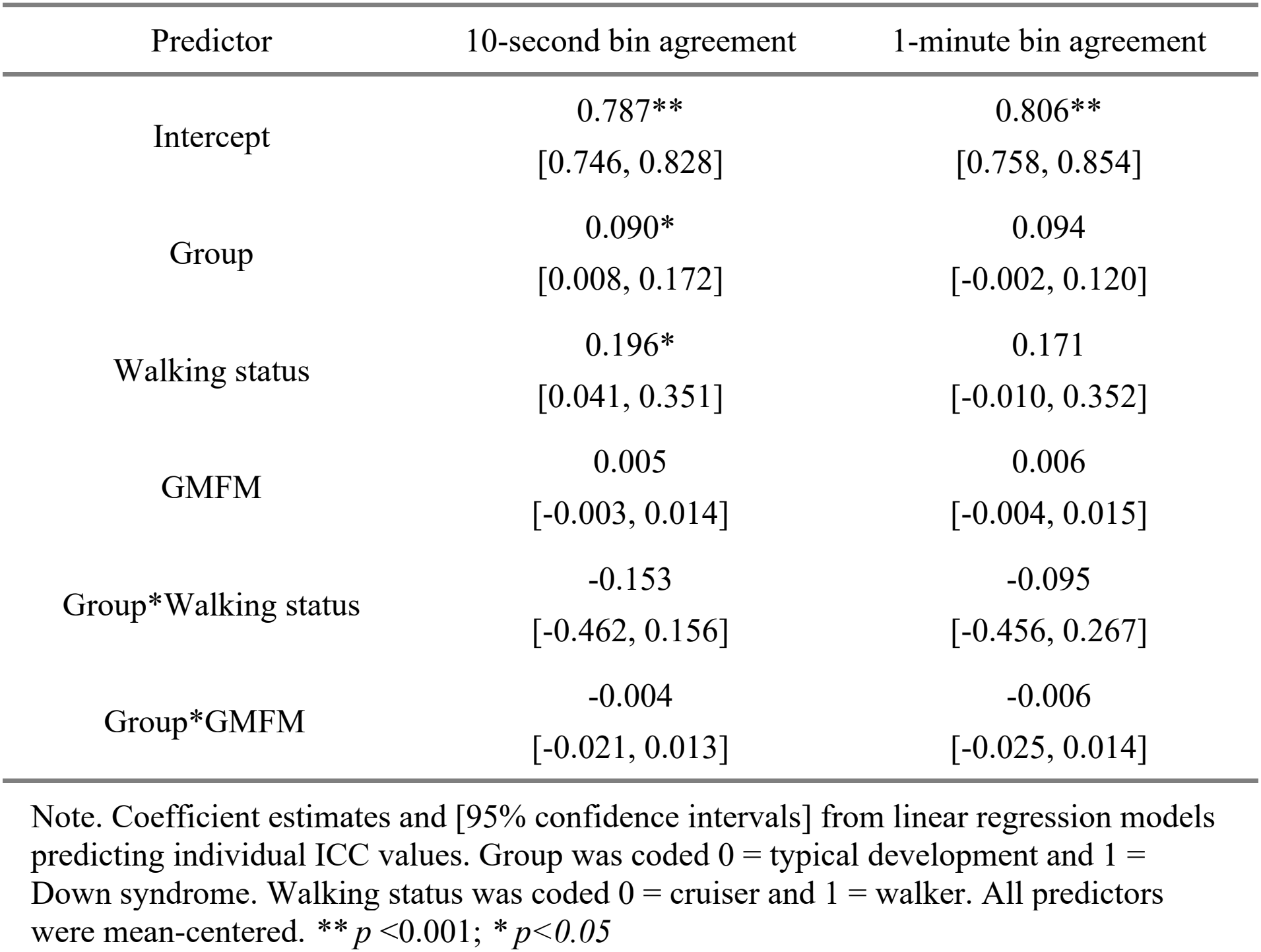
Model Results for Predictors of Bin-Level StepWatch Accuracy.

| Predictor | 10-second bin agreement | 1-minute bin agreement |
|---|---|---|
| Intercept | 0.787**<br>[0.746, 0.828] | 0.806**<br>[0.758, 0.854] |
| Group | 0.090*<br>[0.008, 0.172] | 0.094<br>[-0.002, 0.120] |
| Walking status | 0.196*<br>[0.041, 0.351] | 0.171<br>[-0.010, 0.352] |
| GMFM | 0.005<br>[-0.003, 0.014] | 0.006<br>[-0.004, 0.015] |
| Group*Walking status | -0.153<br>[-0.462, 0.156] | -0.095<br>[-0.456, 0.267] |
| Group*GMFM | -0.004<br>[-0.021, 0.013] | -0.006<br>[-0.025, 0.014] |

Note. Coefficient estimates and [95% confidence intervals] from linear regression models predicting individual ICC values. Group was coded 0 = typical development and 1 = Down syndrome. Walking status was coded 0 = cruiser and 1 = walker. All predictors were mean-centered. *\*\* p* <0.001; *\* p<0.05*

For 1-minute bins, 21 walkers and 2 cruisers were excellent, 5 walkers and 4 cruisers were good, 1 walker and 11 cruisers were moderate and 3 cruisers were poor. There were no significant effects of group, walking status, GMFM, or any interactions.

We noted an extreme outlier: One cruiser with TD had an ICC of 0.019 for 10-second bins and -0.06 for 1-minute bins. Based on the manual coding, this participant took only 22 steps during the 20-minute session. The StepWatch counted 93 steps, most of which were registered during episodes of crawling or being carried by the caregiver.

### Impact of Non-Standard Steps and Non-Upright Locomotion

Non-forward and supported steps were common, accounting for an average of 44% (*SD* = 19%) and 52% (*SD* = 37%) of steps respectively. By definition, nearly all of cruisers’ steps were supported, and many were non-forward as infants cruised sideways. Shuffle and tiptoe steps occurred less frequently, accounting for an average of 9% (*SD* = 7%) and 8% (*SD* = 13%) of steps respectively.

The linear mixed effects model contained a non-significant intercept, indicating the estimated signed difference for 10-s bins with only standard steps was not significantly different from 0 (no evidence of bias between StepWatch and human-coded step counts). The model revealed that signed differences were lower (suggesting undercounting) in bins containing non-forward steps and shuffle steps, and higher (suggesting overcounting) in bins containing non-upright locomotion (Table 3; Supplemental Figure S2). Estimates for both step types had an absolute value less than one, suggesting the error was less than one step missed per 10-second bin. However, the estimate for non-upright locomotion had an absolute value of 1.267, more than one false positive step per bin. There were no significant effects of tiptoe or supported steps.

**Table 3.** Signed Differences for Non-Standard Locomotion.

| Predictor | *B* [95% CI] |
|---|---|
| Intercept | 0.167<br>[-0.066, 0.401] |
| Non-forward steps | -0.439**<br>[-0.620, -0.260] |
| Supported steps | -0.002<br>[-0.166, 0.172] |
| Shuffle steps | -0.605**<br>[-0.783, -0.428] |
| Tip-toe steps | -0.044<br>[-0.293, 0.208] |
| Non-upright locomotion | 1.267**<br>[0.992, 1.545] |

Note. Coefficient estimates and [95% confidence intervals] from the linear mixed model predicting signed differences for 10-s bins. Signed differences were calculated as StepWatch-counted steps minus human-counted steps. Negative values suggest the StepWatch undercounted and positive values suggest the StepWatch overcounted. All predictors were coded 0 = behavior absent from bin, 1 = behavior present in bin. \*\* *p* <0.001

### Upright Filtering

The previous analysis suggested the StepWatch erroneously counts steps during periods of non-upright locomotion; this likely contributes to the lower agreement found in cruisers, who spend more time in non-upright locomotion. Additionally, anecdotal evidence from the infant with the lowest individual ICCs suggests that false positive steps may be registered while the infant is carried by a walking adult. Therefore, we asked whether a posture-based filtering strategy could maximize accuracy. We used the time stamps of the coded upright time to remove individual steps registered by the StepWatch during times where children were not in an upright posture and could not have been taking steps (Figure 2, right column). We then assessed StepWatch accuracy for only the steps registered while children were upright. The filtering strategy maintained excellent agreement for all children (0.982 vs. 0.972) and walkers (0.968 vs. 0.957) while improving the agreement for cruisers (0.899 vs. 0.797; Supplemental Table 1, right column).

## Discussion

Overall, the present study suggests the StepWatch provides valid measurements of natural stepping in toddlers with and without DS, with some caveats. We found that the StepWatch captures both between- and within-child variations in independently walking infants, without additional processing needed. The StepWatch performed less well for infants who could cruise but not walk, especially for identifying fluctuations over the session, likely due to confusion from non-upright locomotion. Despite previously documented differences in gait mechanics (Kubo & Ulrich, 2006; Looper et al., 2006), the StepWatch performed just as well or better in infants with DS compared to infants with TD. Filtering recordings to include only upright periods improved overall agreement, especially for cruisers.

### Recommendations for StepWatch Use in Infants and Toddlers

In prior work, the StepWatch and other wearable trackers have been validated by measuring agreement with ground-truth step counts while individuals walked forward along a straight, continuous path for a few minutes (Gould et al., 2021; Stevens et al., 2024; Wellons et al., 2021). But real-world stepping activity in infants (Cole et al., 2016; Lee et al., 2018)—and even in adults (Glaister et al., 2007; Orendurff et al., 2008)—is intermittent and variable. We were encouraged to find excellent overall agreement even in the context of natural, unprompted locomotor activity: Infants with high true step counts had high StepWatch counts, and infants with low true step counts had low StepWatch counts. Our overall ICC of 0.97 is consistent with the agreement seen in other populations (Hayes et al., 2024; Stevens et al., 2024). This suggests the StepWatch can be used to accurately measure individual differences in stepping activity in infants and toddlers. Although our results suggest that non-forward steps and shuffle steps may be missed by the StepWatch, the magnitude of these inaccuracies were small compared to the overall stepping rates. Thus, we recommend the StepWatch as a valid measure of infant stepping performance.

Another potential use of the StepWatch is to identify the precise timing of steps and how they are distributed across an observation period. The results from this study support use of the StepWatch to capture step timing in children who walk independently. Agreement on the level of 10-second and 1-minute bins showed good to excellent agreement for nearly all walkers. However, bin-level agreement was much more variable for cruisers, with several participants demonstrating moderate to poor agreement. These findings suggest the StepWatch should not be used to identify how steps are distributed across smaller time frames in infants prior to the onset of independent walking.

Our findings provide support for use of the StepWatch use in both children with TD and children with DS. We found similar agreement overall, and higher agreement at the level of 10-second bins, for children with DS, suggesting that DS-related gait differences did not compromise StepWatch agreement. Higher agreement for children with DS may be related to differences in non-upright locomotor behavior. We noted that children with DS more frequently used non-traditional crawling methods such as scooting, which appeared to register fewer steps with the StepWatch than the traditional hands-knees crawling preferred by children with TD.

### Upright Filtering as a Proposed Solution

The largest contributor to StepWatch inaccuracies was non-upright locomotion—the StepWatch often registered false positive steps when infants were crawling. Because pre-walking infants still engage in significant amounts of non-upright locomotion, this is likely a major contributor to decreased accuracy in cruisers. Although it was infrequent during the lab play sessions, we also observed that the StepWatch registered steps when infants were being carried by a caregiver. Therefore, we predicted that accuracy would be higher within the times that infants were known to be upright. Indeed, we found a considerable increase in accuracy for cruisers (from 0.797 to 0.899) when using this filtering method.

This finding suggests posture detection is a potential solution for future work aiming to measure stepping activity in pre-walking infants. In the present study, information about posture was extracted from video. However, this is not feasible for measuring real-world stepping over longer, unobserved time periods. Fortunately, multiple sensor-based systems already exist for automated classification of infant body position (Airaksinen et al., 2022; Franchak et al., 2024; Greenspan et al., 2021). Combining posture detection and step counting systems may provide the most accurate solution for measuring real-world stepping activity in infants; our group is currently assessing such a solution in ongoing work.

### Limitations

Our free play observation provided a rigorous test of the accuracy of the StepWatch in a naturalistic setting. Our testing environment was designed to be comparable to real life, with a cluttered playroom and no explicit instructions. However, we did not measure accuracy during actual real-world activity. The wide variety of environments and activities encountered in everyday life may pose additional challenges to automated activity detection systems (Franchak et al., 2021, 2024). Our ongoing work will evaluate StepWatch accuracy in children’s homes and other everyday settings.

Additionally, as this was a cross-sectional study, we cannot assess whether the StepWatch accurately captures change over time in infants’ stepping activity. This may be an especially important consideration for therapists interested in using real-world stepping as a measure of improvement in walking performance. Future longitudinal studies can evaluate whether the StepWatch is sensitive to change in infants with and without DS.

Finally, although human-coded step counts served as our ground truth, there is actually no gold-standard definition of what counts as a step. For example, we chose to count “shuffle” steps where the foot slid but did not swing off the floor to be consistent with prior studies (Cole et al., 2016), but removing these from the definition would also be reasonable, and investigators may make different decisions based on their research questions. Different definitions of steps could produce different estimates of accuracy; our results should be interpreted with this in mind.

## Conclusion

The present study shows the StepWatch is a valid tool for measuring individual differences and changes over time in natural stepping activity in newly walking toddlers with TD and DS. Incorporating posture information improved overall agreement and offers a promising approach for extending StepWatch use to pre-walking children. This work paves the way for measuring daily step counts in infants and toddlers, moving beyond capacity measures to capture real-world stepping performance and everyday practice and advance our understanding of early walking development.

## Author Note

This research was funded in part by a grant from the National Institutes of Health (R21HD118551) and the USC Center for Music, Brain, and Society Pilot Grant. The authors report no conflict of interest. We thank Aylin Paez, Anaaya Mehra, Minami Sasaki, Jeannie Liu, Emory Schlanger, and Amy Diaz-Rivera for their contributions to data collection and behavioral coding, and Teri Chou for her guidance in using the StepWatch. We extend our warmest gratitude to the children and families who participated in this research.

## Data Availability

All data produced in the present study will be available upon publication.

