## Supplemental Material for "Validation of an accelerometry-based step counter in infants with and without Down syndrome during natural activity"

**Supplemental Table 1.** Overall agreement between StepWatch and human-counted steps

| Comparison | Total session time | Filtered upright-only time |
| --- | --- | --- |
| Overall Agreement | 0.972 [0.951, 0.984] | 0.982 [0.968, 0.990] |
| Walkers | 0.957 [0.909, 0.980] | 0.968 [0.932, 0.985] |
| Cruisers | 0.797 [0.562, 0.914] | 0.899 [0.766, 0.958] |
| Typically developing | 0.969 [0.932, 0.986] | 0.987 [0.971, 0.994] |
| Down syndrome | 0.982 [0.959, 0.993] | 0.969 [0.928, 0.987] |

Note. Intraclass correlation coefficients and [95% confidence intervals].

**Supplemental Figure 1**

Signed differences for bins with and without (A) non-forward steps, (B) supported steps, (C) tiptoe steps, (D) shuffle steps, and (E) non-upright locomotion. Each symbol represents one infant. TD = typical development; DS = Down syndrome.

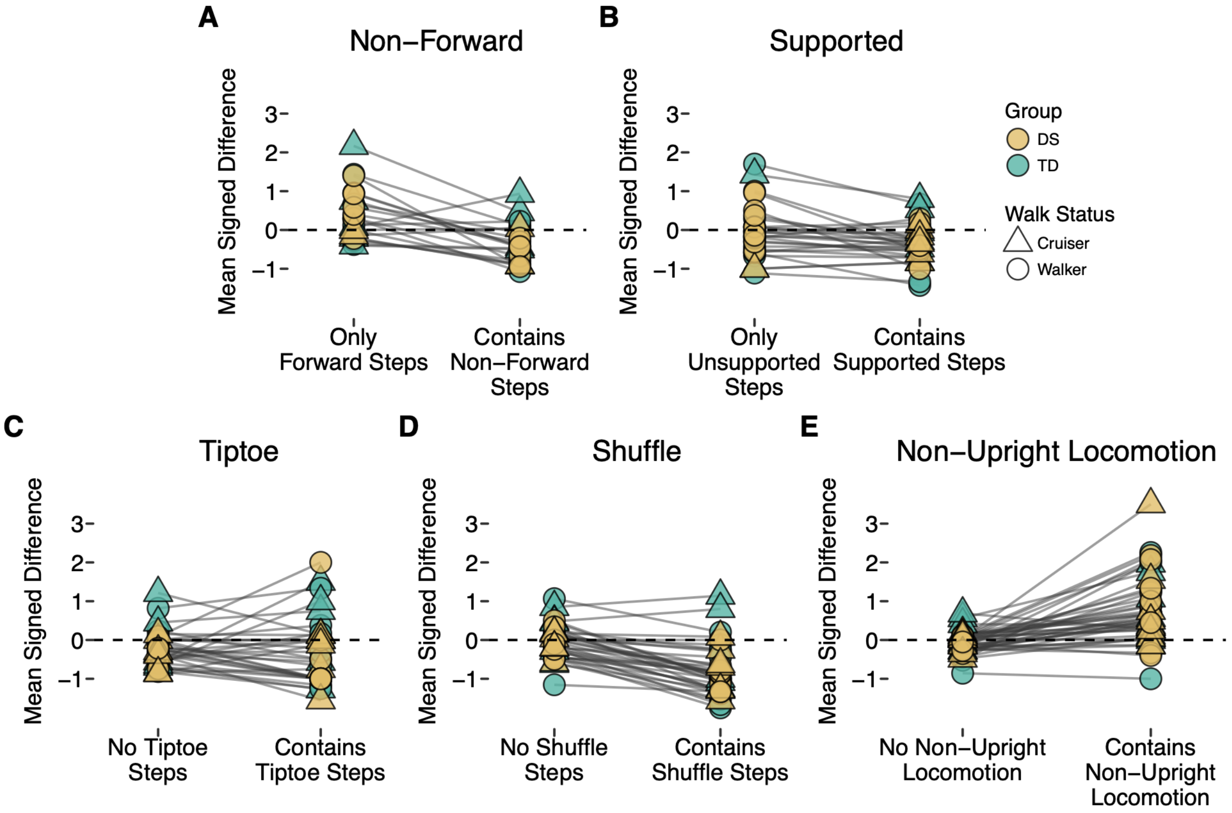
